# Reduced Resting-State Delta Low-gamma Phase–Amplitude Coupling in Epilepsy Patients with High Seizure Frequency Using a Patch-Type EEG Sensor

**DOI:** 10.64898/2026.12.23.26371240

**Authors:** Louis Hioki, Takufumi Yanagisawa, Satoru Oshino, Naoki Tani, Hui Ming Khoo, Koichi Hosomi, Kuriko Kagitani-Shimono, Haruhiko Kishima

## Abstract

**Objective:** Self-reported seizure-frequency estimates can be inaccurate, highlighting the need for physiological markers that could complement clinical assessment and help identify patients with high seizure frequency. We examined whether δ/low-γ phase–amplitude coupling (PAC) quantified from brief resting-state electroencephalography (EEG) recorded using a frontal patch-type sensor differs between patients with higher and lower seizure frequency, with healthy participants as a reference group.

**Methods:** We included 46 healthy participants (healthy group) and 87 patients with epilepsy, classified into either the higher seizure-frequency group [n = 30, >12 seizure days/year] or the lower seizure-frequency group [n = 57, ≤12 seizure days/year]. Resting-state EEG (10 min, eyes closed) was recorded using HARU-2 (three frontal polar channels; 1000 Hz sampling). PAC was quantified with the synchronization index (SI).

**Results:** δ-phase-dependent low-γ amplitude modulation was significant in the healthy group and the lower seizure-frequency group but not in the higher seizure-frequency group. The higher seizure-frequency group had significantly lower δ/low-γ SI than both the healthy and the lower seizure-frequency group in the left frontal bipolar channel (P < 0.05, Wilcoxon rank-sum tests with false discovery rate correction). The higher-versus-lower group difference persisted after adjustment for clinical and recording-related covariates.

**Significance:** Our findings suggest that δ/low-γ PAC measured using brief frontal patch EEG recordings is associated with seizure frequency in patients with epilepsy. Further investigation is warranted to evaluate δ/low-γ PAC as a candidate physiological marker to complement clinical assessment.

## 1. Introduction

Epilepsy is an increasingly prevalent condition worldwide [1] and poses a growing public-health challenge, especially in aging populations [2]. Seizure frequency is a key measure of seizure burden [3]; seizure reduction and seizure freedom are commonly used to evaluate treatment response and guide clinical management [4–6]. Patients with high seizure frequency face a disproportionate burden, including poorer health-related quality of life [7], mental health impairment and substantial socioeconomic consequences [8]. In addition, higher seizure frequency is one of several factors associated with an increased risk of seizure-related injury [9], and the occurrence and frequency of generalized tonic-clonic seizures are major risk factors for sudden unexpected death in epilepsy (SUDEP) [10,11]. Despite its clinical importance, seizure frequency estimates often depend on patient or caregiver self-report, which can be inaccurate due to missed seizures, particularly in those with impaired awareness, postictal amnesia, nocturnal occurrence, or without witnesses [12]. This limitation highlights the need for physiological markers associated with habitual seizure frequency that could complement clinical assessment and help identify patients with high seizure frequency. Prior studies have explored seizure risk estimation using interictal epileptiform discharges (IEDs) on routine electroencephalography (EEG) [13], intracranial high-frequency oscillations (HFOs) [14], and long-term intracranial EEG (iEEG) recorded by responsive neurostimulation (RNS) devices [15,16]. These approaches primarily address seizure risk, seizure forecasting, or preictal-state detection rather than the assessment of habitual seizure frequency. In addition, the presence or frequency of IEDs on routine EEG does not consistently correlate with clinical seizure frequency [17]. Consequently, it remains unclear how features of background activity in brief resting-state EEG recordings relate to habitual seizure frequency in patients with epilepsy.

Phase–amplitude coupling (PAC)—the modulation of high-frequency amplitude by low-frequency phase—can be observed in EEG and local field potentials (LFPs) [18]. In epilepsy, PAC has been reported to change with seizure dynamics [19] and has been explored as a marker for identifying preictal states [20] and for predicting outcomes after focal resection [21]. A previous magnetoencephalography (MEG) study quantified interictal PAC and found that δ/low-γ PAC was reduced in patients with epilepsy compared with healthy controls, suggesting its potential as a biomarker of epileptic state [22]. However, it remains unclear whether interictal PAC also varies with seizure frequency among patients with epilepsy. Also, MEG is expensive, requires specialized infrastructure, and is available only at a limited number of centers [23], limiting its feasibility for repeated measurements in routine clinical practice or home settings. For physiological markers to support repeated clinical assessment, recording time and electrode setup are important practical considerations. A patch-type EEG sensor, which records frontal EEG, is easy to apply and allows repeated recordings in outpatient and home environments [24,25], offering strong potential for clinical implementation. Therefore, in this study, we examined whether δ/low-γ PAC quantified from brief resting-state EEG acquired with a frontal patch-type sensor differs between patients with high and lower seizure frequency, with healthy participants as a reference group.

## 2. Materials and methods

### 2.1. Participants

Between December 2022 and May 2023, we analyzed resting-state EEG recorded with a patch-type sensor in patients with epilepsy of various subtypes and in healthy participants. Patients with epilepsy were recruited from outpatient and inpatient wards, whereas healthy participants were recruited via public advertisement. Epilepsy was diagnosed by epileptologists using clinical semiology and EEG. Given the prior evidence that PAC demonstrates pronounced developmental variation from early childhood to adolescence [27], eligibility was restricted to adults (≥20 years) to minimize potential age-related confounding. Seizure frequency was defined as seizure days per year (seizure days/year), consistent with the metric used in the International League Against Epilepsy (ILAE) seizure outcome scale [4]. Seizure frequency was estimated for the 12 months preceding EEG recording, using seizure diaries as the primary source, prioritizing diary records when sources conflicted, and supplementing incomplete information with medical records and interviews with patients or caregivers. All clinically recognized epileptic seizure types were counted equally. We prespecified 12 seizure days/year (approximately 1 day per month) as the a priori operational cutoff for seizure-frequency classification, based on previous research on the association between seizure frequency and seizure-related injury [28], and classified patients into a lower seizure-frequency group (≤12 seizure days/year) and a higher seizure-frequency group (>12 seizure days/year).

Participant characteristics are summarized in Table 1. This study comprised 46 healthy participants (healthy group) and 87 patients with epilepsy. The epilepsy cohort comprised 57 patients in the lower seizure-frequency group and 30 in the higher seizure-frequency group. Mean age differed across groups (healthy: 49.8 ± 17.1 years; lower seizure-frequency group: 40.0 ± 15.6 years; higher seizure-frequency group: 39.5 ± 14.4 years; one-way analysis of variance (ANOVA), *P* = 0.0040). All patients with epilepsy were receiving antiseizure medications at the time of EEG recording. Additional epilepsy-related clinical variables, including seizure characteristics, antiseizure medication profiles, and prior epilepsy surgery, are summarized in Supplementary Table 1.

**Table 1.** Participant characteristics.

| Variable |  | Healthy | Lower seizure-frequency | Higher seizure-frequency | P value |
|---|---|---|---|---|---|
| Age | years, mean ± SD | 49.8 ± 17.1 | 40.0 ± 15.6 | 39.5 ± 14.4 | 0.004 |
| Sex: female, | n (%) | 27 (58.7%) | 24 (42.1%) | 17 (56.7%) | 0.2 |
| Sex: male | n (%) | 19 (41.3%) | 33 (57.9%) | 13 (43.3%) |  |
| Type of epilepsy: generalized | n (%) |  | 9 (15.8%) | 3 (10.0%) |  |
| Type of epilepsy: focal | n (%) |  | 37 (64.9%) | 26 (86.7%) | 0.207 |
| Focus laterality: right | n (%) |  | 14 (24.6%) | 8 (26.7%) | 0.787 |
| Focus laterality: left | n (%) |  | 18 (31.6%) | 13 (43.3%) |  |
| Focus laterality: unknown | n (%) |  | 5 (8.8%) | 5 (16.7%) |  |
| Type of epilepsy: unknown | n (%) |  | 11 (19.3%) | 1 (3.3%) |  |
| Epilepsy duration, | years, median [IQR] |  | 14.0 [7.0-23.8] | 18.0 [9.8-26.8] | 0.36 |
| Seizure days/year | median [IQR] |  | 1.0 [0.0-3.0] | 30.0 [24.0-57.0] | <0.001 |
| IED present | n (%) |  | 1 (1.8%) | 11 (36.7%) | <0.001 |
| Number of ASMs | median [IQR] |  | 2 [1-3] | 3 [2-4] | 0.044 |

Age was compared among the three groups using one-way ANOVA, whereas continuous or ordinal variables were compared using the Wilcoxon rank-sum test for two-group comparisons. Categorical variables were compared using Fisher’s exact test or the Fisher–Freeman–Halton exact test, as appropriate. Abbreviations: healthy, healthy group; lower seizure-frequency, lower seizure-frequency group; higher seizure-frequency, higher seizure-frequency group. ANOVA, analysis of variance; ASM, antiseizure medication; IED, interictal epileptiform discharge; IQR, interquartile range; SD, standard deviation.

### 2.2 Ethics approval

This study was approved by the institutional review board (approval number: 19312-6) in accordance with the Declaration of Helsinki, and was registered in the UMIN Clinical Trial Registry (UMIN000047427). All participants (or their legal guardians) provided written informed consent prior to study enrollment.

### 2.3 Data acquisition and preprocessing

EEG was recorded with a patch-type sensor during 10 min of quiet, eyes-closed rest in a seated position. Participants were required to remain awake throughout. The sampling rate was 1000 Hz. Six frequency bands were analyzed: 1–3 Hz (δ), 4–7 Hz (θ), 8–13 Hz (α), 13–30 Hz (β), 35–55 Hz (low-γ), and 65–90 Hz (high-γ). All recordings were conducted in a 60-Hz mains-frequency region, where 50-Hz mains power is not used. To avoid contamination from electrical mains interference around 60 Hz, the 55–65 Hz range was excluded from analysis. Preprocessing included a 0.5-Hz high-pass filter (2nd-order Butterworth IIR) and band-pass filters for each frequency band (zero-phase least-squares FIR; EEGLAB eegfilt applied with filtfilt; filter orders: δ = 3000, θ = 750, α = 375, β = 228, low-γ = 84, high-γ = 45). Artifact-containing epochs were rejected by visual inspection, including high-frequency repetitive activity from electromyography (EMG) contamination and non-physiological rapid baseline fluctuations from mechanical noise. Artifacts were reviewed independently by multiple raters blinded to group information, and final decisions were made by consensus.

#### 2.3.1 A patch-type EEG sensor

EEG recordings were performed using a wireless patch-type sensor, “HARU-2” (PGV Inc., Tokyo, Japan) (Fig. 1). This Class II medical device has received approval from Japan’s Pharmaceuticals and Medical Devices Agency (PMDA), ensuring measurement capabilities comparable to standard clinical EEG systems. It records three EEG channels (ChL: Left, ChZ: Center, ChR: Right) at a sampling rate of 1000 Hz. Detailed hardware and acquisition specifications, including electrode positions and filter specifications, are provided in Supplementary Table 2. The ground/reference electrode was placed on the earlobe. The disposable electrode sheets were designed for skin comfort and biocompatibility [29,30]. Before recording, the skin was cleaned with alcohol to improve electrode–skin contact. Previous validation studies demonstrated the system’s utility in detecting neuropsychiatric biomarkers with high precision [26].

**Figure 1.** Patch-type EEG sensor “HARU-2” (PGV Inc., Tokyo, Japan), used for frontal resting-state recordings. (A) Sensor placement during EEG recording. (B) Bottom view of the sensor showing the electrode configuration.

### 2.4 Analysis methods

We analyzed two bipolar derivations: ChL–ChZ and ChR–ChZ. The ChL–ChZ derivation was defined as the left frontal bipolar (Left), and ChR–ChZ as the right frontal bipolar (Right). We calculated the power spectrum for each bipolar channel by applying a Welch-based algorithm, using pspectrum in MATLAB R2017b. A frequency resolution of 1 Hz was used to obtain detailed spectral estimates. The δ/α power ratio was calculated and log10-transformed as a simple spectral proxy of reduced vigilance or drowsiness. The measurement data—approximately 600 s per participant—were then separated into non-overlapping 10-s epochs (to ensure multiple δ cycles per window for stable PAC estimation). To remove edge effects, the first and last 10-s epochs were discarded.

To evaluate PAC strength between high-frequency amplitude and low-frequency phase, we calculated the Synchronization Index (SI) [31]. Although SI is mathematically a phase-synchronization measure, it can be used to quantify PAC by first converting the high-frequency amplitude envelope into an instantaneous phase signal. Specifically, the instantaneous phase of the low-frequency signal was extracted using the Hilbert transform. The amplitude envelope of the high-frequency signal was also extracted using the Hilbert transform, and an additional Hilbert transform was then applied to this amplitude envelope to obtain its instantaneous phase. SI was calculated as the phase synchronization between the low-frequency phase and the phase of the high-frequency amplitude envelope using the following equation (1):

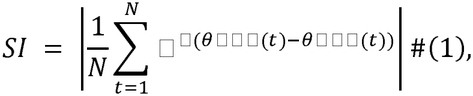

where *N* represents the number of time points for analysis in each epoch (10 s). SI values range from 0 (complete desynchronization) to 1 (complete synchronization), as detailed in prior work [31]. We calculated SI values for eight phase–amplitude band pairs per bipolar channel, coupling the phase of δ, θ, α, and β with the amplitude of low-γ and high-γ. SI values were then averaged across epochs for each frequency pair. After averaging the SI values across all 10-s epochs for each bipolar channel within each participant, we compared the resulting PAC strengths between each group. To assess whether PAC exceeded chance level, we computed phase-shuffled surrogate SI values for each epoch and compared true and shuffled SI within each group (Text S1). We also performed a δ-phase–locked low-γ power analysis to determine whether the scalar SI finding was accompanied by an observable phase-dependent modulation pattern (Text S2). As an exploratory analysis, Spearman’s rank correlations were used to examine the associations of seizure frequency with left δ/low-γ SI. To determine whether available clinical covariates explained the difference in left δ/low-γ SI between the lower and higher seizure-frequency groups, we performed a covariate-adjusted linear regression analysis using logit-transformed left δ/low-γ SI as the dependent variable. The model included seizure-frequency group, age, sex, epilepsy duration, number of ASMs, benzodiazepine/barbiturate use (which may influence resting-state oscillatory activity), IED presence, and artifact exclusion rate (Text S3). As a supplementary exploratory analysis, we computed bilateral mean δ/low-γ SI by averaging the values from the left and right bipolar channels within each participant and compared this measure across groups. To evaluate potential age confounding, we conducted an age-adjusted regression analysis of logit-transformed left δ/low-γ SI for contrasts between the higher seizure-frequency group and the healthy group and between the higher and lower seizure-frequency groups, and an age-balanced matching sensitivity analysis (Text S5). In artifact-related sensitivity analyses, we excluded participants with >20% visually rejected epochs or outlying low-γ power and repeated the primary left δ/low-γ SI group comparison (Text S6). To evaluate the influence of high-amplitude δ activity and blink-like slow transients, we repeated the primary analysis after excluding epochs with extreme δ-envelope or slow-band peak-to-peak amplitudes (Text S7). To examine whether the δ/low-γ PAC findings were attributable to nonsinusoidal δ-waveform properties, we quantified δ-waveform asymmetry and sharpness (Text S8). For notation, the phase and amplitude of each band were described as phase/amplitude. For example, the coupling of the phase in the δ band and amplitude in the low-γ band is expressed as δ/low-γ.

### 2.5 Statistical analysis

All statistical analyses were performed in MATLAB R2017b (MathWorks, Natick, MA, USA). The significance level was set at *P* < 0.05. Sample size estimation was conducted using G*Power. Based on our prior study [22], the expected effect size was set to Cohen’s d = 0.44, with 80% power for a two-sided test. SI values were nonnormally distributed (Anderson–Darling test, P < 0.001), and we therefore used nonparametric tests for group comparisons. We assumed a Wilcoxon rank-sum test for comparisons between healthy participants and patients with epilepsy and set an allocation ratio of 1:2 (healthy:epilepsy) to accommodate planned subgroup analyses by seizure frequency. Under these assumptions, the required sample size was 41 healthy participants and 82 patients with epilepsy. The final recruited sample (46 healthy participants and 87 patients with epilepsy) met these requirements. However, because the effect size from the prior study was derived from comparisons between patients with epilepsy and healthy groups, an a priori effect-size estimate for our seizure-frequency-based comparisons (higher seizure-frequency group vs healthy group; higher vs lower seizure-frequency group) was unavailable. Therefore, seizure-frequency discrimination analyses should be interpreted as a proof-of-concept evaluation. For group comparisons of participant characteristics, age was compared among the three groups using one-way ANOVA, whereas continuous or ordinal variables were compared using the Wilcoxon rank-sum test for two-group comparisons. Categorical variables were compared using Fisher’s exact test or the Fisher–Freeman–Halton exact test, as appropriate. To test phase-dependent modulation of low-γ amplitude, we divided δ phase into six equal bins and applied a one-way repeated-measures ANOVA to the binned low-γ amplitudes within each participant. *P* values were adjusted using the Holm method across bipolar channels. Overall group differences among healthy participants, the lower seizure-frequency group, and the higher seizure-frequency group were assessed using the Kruskal–Wallis test. Pairwise comparisons among the three groups were then performed using two-sided Wilcoxon rank-sum tests to evaluate whether SI differed in the higher seizure-frequency group compared with the lower seizure-frequency group and healthy participants. *P* values were adjusted using the Benjamini–Hochberg false discovery rate (FDR) correction across all tested phase–amplitude pairs, bipolar channels, and group comparisons.

## 3. Results

### 3.1 Frontal EEG power comparison

When we computed the group-averaged power spectral density, we observed no apparent differences among the three groups (Fig. 2A). Consistently, comparisons of band-specific mean power across groups showed no significant differences in any frequency band (two-sided Wilcoxon rank-sum tests, FDR; Fig. 2B, Supplementary Tables 6 and 7). Neither δ power, α power, nor the log10-transformed δ/α power ratio differed significantly among the three groups in either bipolar derivation (Kruskal–Wallis test, all P > 0.05; Supplementary tables 8 and 9).

**Figure 2.**
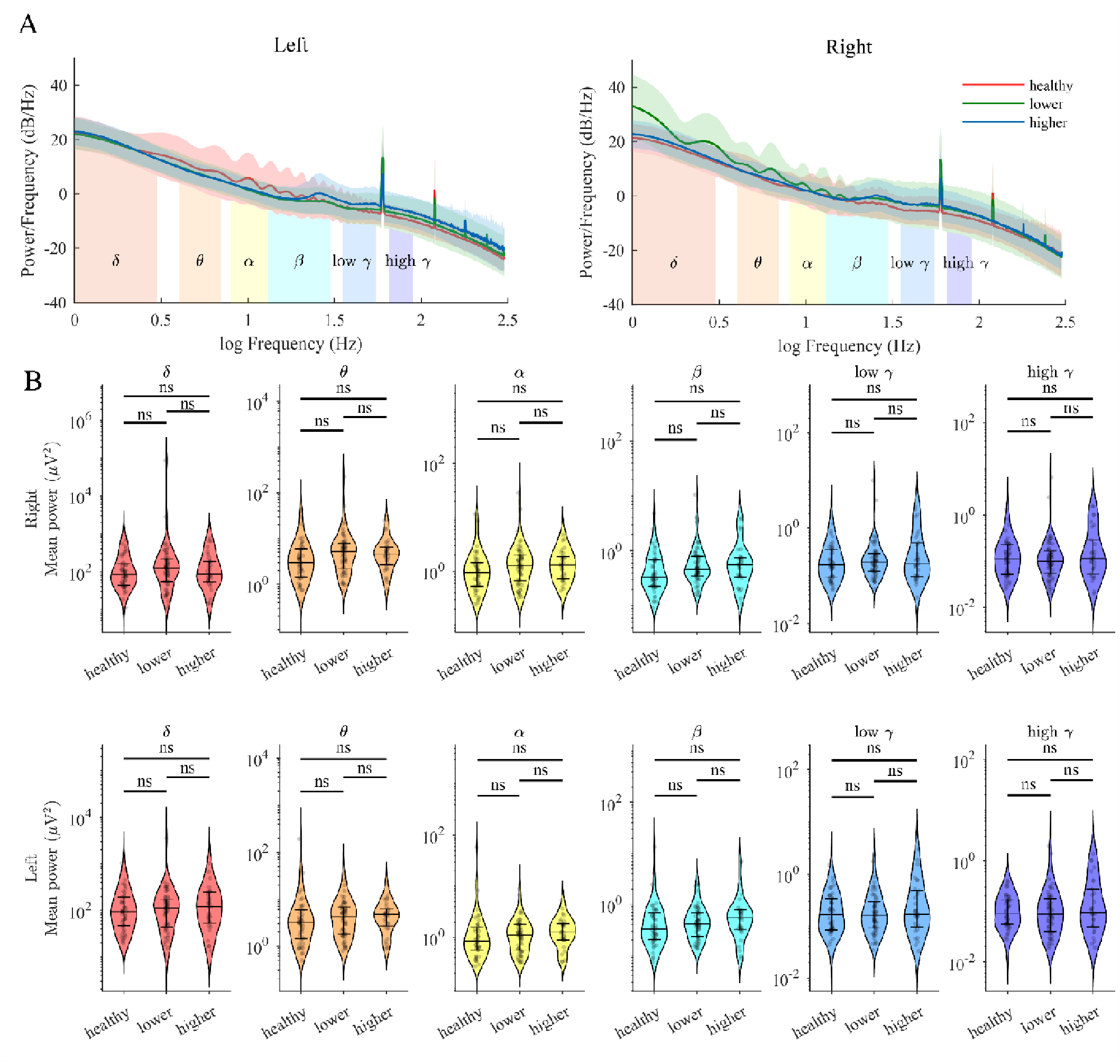
(A) Power spectral density for healthy group (n = 46), lower seizure-frequency group (n = 57), and higher seizure-frequency group (n = 30). Solid lines represent the mean PSD, and the shaded regions indicate the 95% confidence interval. (B) Comparison of mean band power across frequency bands. The horizontal line indicates median and error bars indicate the interquartile range (IQR). Pairwise group differences were assessed using Wilcoxon rank-sum tests (two-sided, FDR). Abbreviations: ns, not significant; Left, left frontal bipolar; Right, right frontal bipolar; healthy, healthy group; lower, lower seizure-frequency group; higher, higher seizure-frequency group.

### 3.2. Phase-Amplitude Coupling

When low-γ power was phase-locked to the δ-wave peak, a representative healthy participant and a representative patient in the lower seizure-frequency group showed a clear increase in low-γ power around the δ peak in both bipolar channels. In contrast, a representative patient in the higher seizure-frequency group showed no such increase (Fig. 3A, top). Phase-binning low-γ amplitude into six δ-phase bins (−π to π) revealed significant phase-dependent modulation in both bipolar channels for the healthy participant and the patient in the lower seizure-frequency group (one-way repeated-measures ANOVA with Holm correction, P < 0.001; Fig. 3A, bottom). No significant phase-dependent modulation was observed in either bipolar channel for the patient in the higher seizure-frequency group. At the group level, peak increases in δ-phase–locked low-γ power observed in the healthy group and the lower seizure-frequency group were attenuated in the higher seizure-frequency group, particularly in the left frontal bipolar channel (Fig. 3B, top). Likewise, δ-phase binning of low-γ amplitude demonstrated significant phase-dependent modulation in both channels for the healthy group and the lower seizure-frequency group [P < 0.001, one-way repeated measures ANOVA with Holm correction; healthy group: left F(5,225) = 8.34, right F(5,225) = 8.15; lower seizure-frequency group: left F(5,280) = 8.66, right F(5,280) = 10.39], whereas no significant modulation was observed in either channel for the higher seizure-frequency group (Fig. 3B bottom).

**Figure 3.**
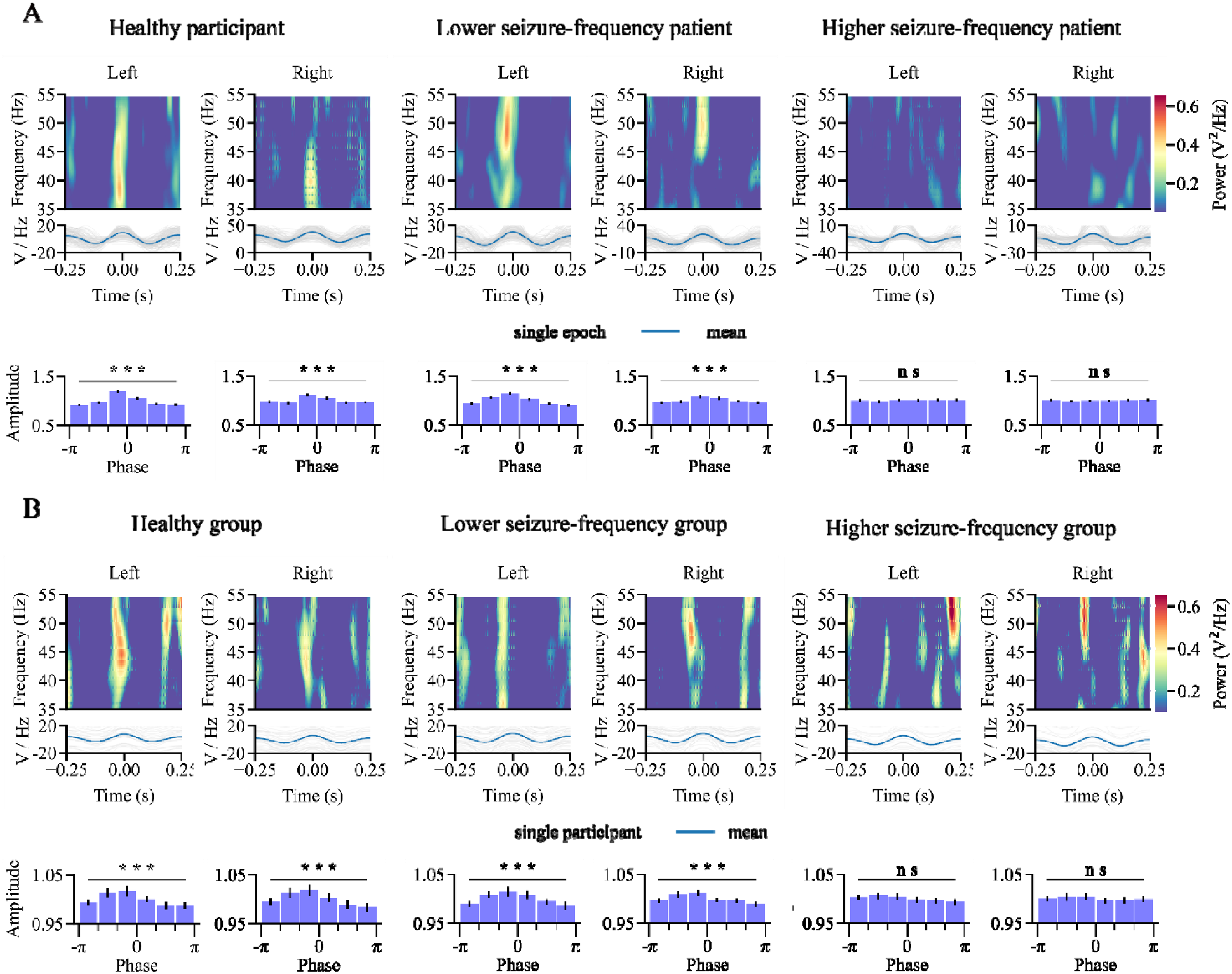
(A) Representative examples from a healthy participant (left column), a patient in the lower seizure-frequency group (middle column), and a patient in the higher seizure-frequency group (right column). (top) Time-frequency plot of mean power modulation time-locked to the δ peak. (middle) Peak-locked average δ waveform. (bottom) Low-γ amplitude binned by δ phase (six equal-width phase bins spanning −π to π). Error bars indicate 95% CI. (B) Group-averaged results for each group, shown in the same layout as in (A). (***P < 0.001, one-way repeated measures ANOVA with Holm correction). Abbreviations: ns, not significant; CI, confidence interval; Left, left frontal bipolar; Right, right frontal bipolar.

Comparisons of true SI with shuffled SI across frequency bins showed that the healthy group and the lower seizure-frequency group had significantly higher true SI than shuffled SI across all 12 frequency-bins within the δ (1–3 Hz) phase and low-γ (35–55 Hz) amplitude bins. In contrast, the higher seizure-frequency group showed significance in only a small subset of bins (Left: 1/12; Right: 2/12), without a consistent pattern of significant differences (two-sided Wilcoxon signed-rank test, FDR; Fig. S1).

#### 3.2.1 Frontal resting-state PAC was reduced in the higher seizure-frequency group

A significant overall group difference was observed in mean δ/low-γ SI in the left frontal bipolar channel (P = 0.014, Kruskal–Wallis test, FDR). δ/low-γ SI in the left frontal bipolar channel was significantly lower in the higher seizure-frequency group (n = 30, median [IQR] 0.015 [0.011, 0.027]; mean 0.021 [95% CI 0.013–0.030]) than in the lower seizure-frequency group (n = 57, median [IQR] 0.029 [0.016, 0.043]; mean 0.043 [95% CI 0.029–0.057]) (*P* = 0.025, rank-biserial correlation = 0.43, two-sided Wilcoxon rank-sum tests, FDR). A similar reduction was observed compared with the healthy group (n = 46, median [IQR] 0.028 [0.018, 0.047]; mean 0.044 [95% CI 0.030–0.059]) (P = 0.025, rank-biserial correlation = 0.47, two-sided Wilcoxon rank-sum test, FDR; Fig. 4). No significant overall group differences were observed for right frontal δ/low-γ SI. SI results for all tested phase–amplitude band pairs in both bipolar channels are provided in Supplementary Tables 10 and 11. In an exploratory analysis, seizure frequency showed an inverse correlation with left δ/low-γ SI (Spearman’s ρ = −0.25, P = 0.019). In the covariate-adjusted analysis of 86 patients with complete data, the higher seizure-frequency group remained associated with lower left δ/low-γ SI after adjustment for the measured clinical covariates (β = −0.67, 95% CI −1.256 to −0.076, P = 0.027; Text S3). In a supplementary analysis, bilateral mean δ/low-γ SI was significantly lower in the higher seizure-frequency group than in the healthy group, whereas the difference between the higher and lower seizure-frequency groups did not reach statistical significance (Text S4, Fig. S2). Age-adjusted regression and sensitivity analyses yielded consistent results for left δ/low-γ SI (Text S5). Analyses addressing artifact burden, slow transients, and δ-waveform shape yielded consistent findings for left δ/low-γ SI (Texts S6–S8).

**Figure 4.**
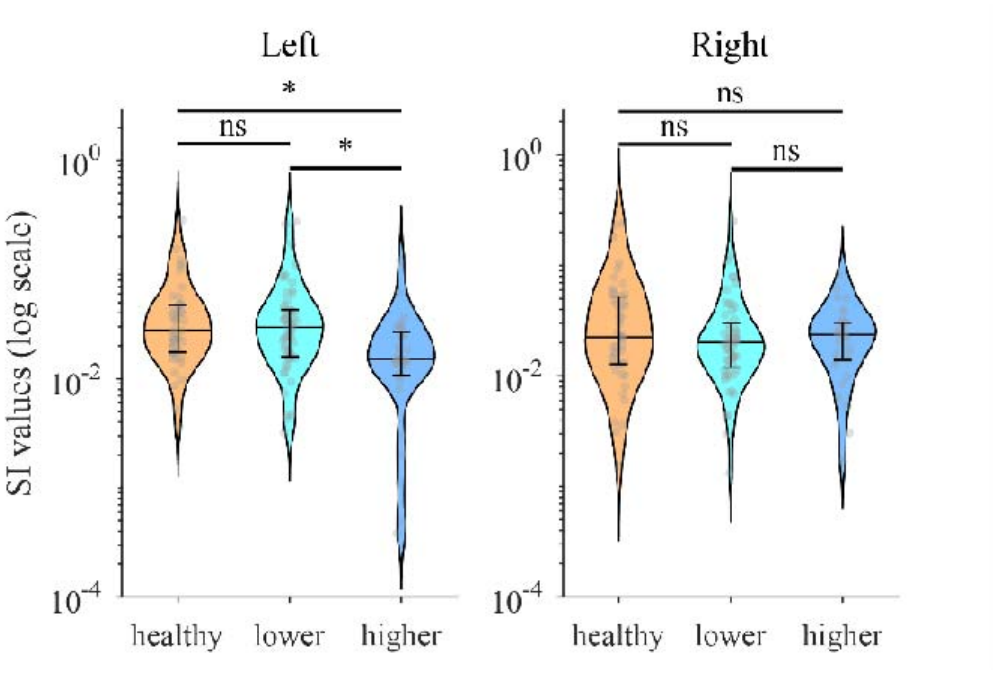
Comparison of synchronization index (SI) values for δ/low-γ across groups (n as in Fig. 2) The horizontal line indicates median; error bars indicate the interquartile range (IQR) (Left: healthy group vs higher seizure-frequency group, *P < 0.05; lower seizure-frequency group vs higher seizure-frequency group, *P < 0.05, two-sided Wilcoxon rank-sum tests, with FDR correction across 48 tests). Abbreviations: ns, not significant; Left, left frontal bipolar; Right, right frontal bipolar; healthy, healthy group; lower, lower seizure-frequency group; higher, higher seizure-frequency group; FDR, false discovery rate.

#### 3.2.2 Comparisons of δ/low-γ SI by focus laterality and epilepsy type

To examine whether PAC differed by focus laterality, we compared δ/low-γ SI between the focus side and non-focus side bipolar channels in patients with focal epilepsy (n = 53). No significant differences were observed (P = 0.28, two-sided Wilcoxon signed-rank test; Fig. S3). We also compared δ/low-γ SI between patients with focal epilepsy (n = 63) and those with generalized epilepsy (n = 12) and observed no significant differences in either bipolar channel (Left: P = 0.90, Right: P = 0.36, two-sided Wilcoxon rank-sum test; Fig. S4).

#### 3.2.3 Association between δ/low-γ PAC and IEDs

To assess the association of IEDs with PAC, we compared δ/low-γ SI between patients in the higher seizure-frequency group with IEDs (n = 11) and those without IEDs (n = 19). No significant differences were found in either bipolar channel (Left: P = 0.18, Right: P = 0.078, two-sided Wilcoxon rank-sum tests; Fig. S5). In addition, within the higher seizure-frequency group, δ/low-γ SI was not significantly correlated with IED rate (Left: P = 0.20, ρ = −0.24, Right: P = 0.13, ρ = −0.28, two-sided Spearman’s rank correlation).

## 4. Discussion

In this study, we found that δ/low-γ PAC was reduced in patients with high seizure frequency, as measured during a brief interictal resting-state EEG recording using a simple frontal patch-type sensor. Notably, spectral power did not differ significantly across groups, whereas PAC differed significantly between the higher seizure-frequency group and both comparison groups. The lower SI values in the higher seizure-frequency group were also reflected in the δ-phase–locked low-γ power profiles, which showed a less pronounced increase around the δ peak, particularly in the left frontal bipolar derivation. A previous MEG study has shown that interictal PAC differs between patients with epilepsy and healthy participants [22]. Our findings extend this work by suggesting that frontal δ/low-γ PAC measured during brief interictal resting-state recording with a patch-type EEG sensor is associated with seizure frequency in patients with epilepsy and may provide complementary information to identify patients with high seizure frequency. With further validation, this approach could help prioritize patients for a more detailed clinical assessment of seizure burden. To our knowledge, few studies have examined physiological markers associated with seizure frequency using brief EEG recordings limited to frontal derivations. The short recording duration and limited electrode setup may facilitate repeated assessments using patch-type EEG in outpatient and home settings, providing a practical rationale for investigating PAC under these recording conditions. This study is significant because it provides a basis for evaluating whether δ/low-γ PAC measured through repeated frontal patch EEG recordings can detect changes in seizure frequency within individual patients and thereby complement clinical assessments of seizure burden and treatment response.

Additional analyses were performed to examine the robustness of the association to measured confounding and the prespecified dichotomous classification. The association between the higher seizure-frequency group and lower left δ/low-γ SI persisted after adjustment for measured clinical covariates, including ASM burden, IED presence, artifact exclusion rate, and epilepsy duration. This finding indicates that the observed association was not explained by the measured covariates, although it does not establish that reduced PAC reflects seizure frequency independently of all related clinical factors. The weak inverse association between seizure frequency and left δ/low-γ SI in the continuous analysis suggests that the observed relationship was not restricted to the prespecified dichotomous cutoff; however, the modest correlation provides only limited support for a continuous relationship between seizure frequency and SI.

Phase–amplitude coupling integrates cross-frequency activity and coordinates interactions between local and large-scale networks [32,33], supporting higher cognitive functions such as learning and memory [32,34,35]. Epilepsy is increasingly viewed as a disorder of distributed network dysfunction that persists during the interictal state. Recent work has shown that coupling between hippocampal IEDs and cortical spindles during non-rapid eye movement sleep can promote the spread of pathological network activity. Closed-loop stimulation timed to hippocampal discharges can disrupt this coupling, attenuate network expansion, and rescue spatial-memory deficits—implicating abnormal interictal coupling as a mechanistic contributor to network dysfunction and cognitive impairment [36]. Consistent with this framework, a MEG study reported widespread reductions in resting-state functional connectivity in patients with epilepsy compared to that in healthy controls, with stronger impairment in patients with higher seizure frequency [37]. Together, these findings raise the possibility that reduced δ/low-γ PAC may be associated with broader interictal network dysfunction.

γ oscillations are largely generated by inhibitory circuits centered on parvalbumin (PV)-positive interneurons [38,39]. Loss of PV interneurons has been reported in epilepsy [40,41], and reduced PV-interneuron excitability can impair γ-generating circuitry and increase seizure frequency [42]. In a rat model of temporal lobe epilepsy, disruption of rhythmic firing patterns of hippocampal PV interneurons was associated with reduced coupling between low-frequency oscillations and slow γ (30–60 Hz), accompanied by impaired spatial memory [43]. These experimental findings suggest that inhibitory-circuit dysfunction may contribute to reduced PAC in epilepsy.

Collectively, these studies suggest two plausible mechanisms for reduced δ/low-γ PAC in epilepsy: distributed network dysfunction and impaired γ synchronization related to inhibitory-circuit dysfunction. However, the present study did not directly assess network connectivity or PV-interneuron function; therefore, these mechanistic interpretations remain hypothetical and require evaluation in future multimodal and experimental studies. Because δ/γ PAC has also been associated with higher-order cognitive functions in healthy individuals [44], future studies incorporating neuropsychological assessments are needed to examine whether reduced PAC is associated with cognitive dysfunction in epilepsy.

One possible explanation for why PAC was significantly reduced only in patients with higher seizure frequency is that network dysfunction may scale with seizure frequency, reaching a magnitude detectable as reduced PAC in the higher seizure-frequency group. Supporting this interpretation, a MEG study reported that resting-state functional connectivity in epilepsy decreases with higher seizure frequency and longer disease duration [37]. However, because the present study is cross-sectional, we cannot determine whether reduced PAC reflects chronic changes from cumulative burden and disease duration, or instead tracks within-individual fluctuations in seizure frequency. Future longitudinal studies are necessary to test this seizure-frequency–associated model and evaluate treatment responsiveness—such as improvements following surgery or medication adjustments—to relate PAC changes to clinical dynamics over time.

In this study, a significant reduction in δ/low-γ SI was observed in the left frontal bipolar channel, whereas the right frontal bipolar channel did not show a statistically significant group difference. Asymmetric distribution of seizure foci does not readily explain this left-sided finding: in focal epilepsy, δ/low-γ SI did not differ between the focus-side and non-focus-side. The left-sided PAC reduction may reflect left-dominant network dysfunction, as a previous study in temporal lobe epilepsy shows more pronounced connectivity loss in the left hemisphere regardless of focus laterality [45]. However, our data do not allow firm conclusions regarding hemispheric dominance.

### 4.1 Limitations

This study has several limitations. First, seizure-frequency classification was based primarily on seizure diaries, supplemented by medical records and patient or caregiver interviews, and was susceptible to underreporting and misclassification. All clinically recognized seizure types were counted equally, although their clinical significance may differ. Accordingly, the present findings show that PAC differed between groups defined by available clinical estimates of seizure frequency, but do not show that PAC estimates true seizure burden more accurately than conventional clinical history.

Second, although the association remained significant after adjustment for the selected clinical and recording-related covariates, residual confounding from unmeasured or incompletely controlled factors cannot be excluded. All patients were receiving ASMs, and adjustment for ASM number and benzodiazepine/barbiturate use does not fully account for medication-specific effects, doses, or serum concentrations. Although age-adjusted and age-matched analyses yielded consistent findings, healthy participants were older than patients with epilepsy. Within the higher seizure-frequency group, SI did not differ significantly by IED presence and was not significantly correlated with IED rate. The difference between the higher and lower seizure-frequency groups also remained significant after adjustment for IED presence and other covariates. However, these subgroup findings do not exclude an IED contribution to the between-group PAC difference, particularly given the higher IED prevalence in the higher seizure-frequency group.

Third, although EEG-based vigilance proxies did not differ significantly among groups, subtle differences in drowsiness or microsleep could not be excluded. Future studies should incorporate more direct assessment of vigilance during recording. Fourth, visual artifact rejection may introduce rater dependence; future studies could reduce this limitation through prespecified criteria, inter-rater reliability assessment, and automated artifact detection. Although the findings were robust to multiple sensitivity analyses, residual effects of waveform shape, transient artifacts, and myogenic contamination cannot be excluded. Fifth, the restricted frontal coverage of the HARU-2 system precluded characterization of the spatial distribution of the observed PAC difference. Future studies using standard 10–20 scalp EEG recordings are needed to characterize its spatial distribution and cross-system agreement. Sixth, the single-center design, absence of an independent validation cohort, and imbalanced and partly unclassified epilepsy subtypes limit generalizability and subtype-specific conclusions. Replication in independent cohorts with broader representation of epilepsy subtypes is needed.

Finally, the cross-sectional design precludes causal inference and does not establish whether within-individual changes in PAC track changes in seizure frequency or treatment response. Test–retest reliability was not assessed, so the reproducibility of PAC across recording sessions remains unknown. Longitudinal and intervention studies, with explicit consideration of medication changes, are needed to evaluate these relationships. The reliability and practical utility of repeated assessments in outpatient and home settings also require validation. Overall, multicenter replication, longitudinal follow-up, and explicit assessment of medication effects will be necessary to support generalization and clinical translation of these findings.

## 5. Conclusions

δ/low-γ PAC quantified from brief frontal resting-state EEG acquired with a patch-type sensor was reduced in patients with epilepsy who had high seizure frequency. These findings support further investigation of δ/low-γ PAC as a candidate physiological marker to complement clinical assessment of seizure frequency. Independent multicenter and longitudinal validation is needed to establish reproducibility and clinical utility.

## Data availability statement

The data and analysis code that support the findings of this study are available on request from the corresponding author. The data are not publicly available because they contain information that could compromise research participants’ privacy and/or consent.

## Ethics approval statement

This study was approved by the institutional review board (approval number: 19312-6) in accordance with the Declaration of Helsinki. All participants (or their legal guardians) provided written informed consent prior to study enrollment.

## Acknowledgements

We thank Aya Kambara and Nobuhiko Mori for assistance with data acquisition. We also thank Shusuke Yoshimoto (Director, PGV Inc.) and PGV Inc. for technical support. We thank Yuka Hioki for serving as the model for the device photograph.

## Author contributions

T.Y. (corresponding author) designed the study. L.H. performed the research, wrote the manuscript and prepared all the figures and tables. T.Y., S.O., N.T., H.M.K., K.H., K.K.-S. and H.K. reviewed the manuscript.

