## Supplementary Material for "Reduced Resting-State Delta Low-gamma Phase–Amplitude Coupling in Epilepsy Patients with High Seizure Frequency Using a Patch-Type EEG Sensor"

Text S1: Method to assess shuffled SI

To assess whether SI values exceeded chance levels, the EEG signals were band-pass filtered using zero-phase least-squares finite impulse response filters implemented with the EEGLAB eegfilt function and applied bidirectionally using filtfilt. The sampling frequency was 1,000 Hz, and the filter order for each frequency band was defined as $3\left\lfloor1000/f_{\mathrm{low}} \right\rfloor$, where $f_{\mathrm{low}}$denotes the lower cutoff frequency of the corresponding band. Twelve overlapping 2-Hz phase-frequency bands, ranging from 1–3 to 12–14 Hz in 1-Hz increments, and six overlapping 50-Hz amplitude-frequency bands, ranging from 35–85 to 60–110 Hz in 5-Hz increments, were analyzed.

For each 10-s epoch, a phase-shuffled SI was generated by splitting the low-frequency phase time series at a randomly selected time point within the epoch and swapping the two resulting parts. The shuffled SI values were then averaged across all epochs to estimate the chance-level SI. For each group, true SI and shuffled SI were compared for each frequency-bin combination using a two-sided Wilcoxon signed-rank test.

Text S2: Method of phase-locked power analysis

EEG was segmented into 4-s epochs, and band-pass filters were applied to isolate the δ band (1–3 Hz) and the low-γ band (35–55 Hz). Using the Hilbert transform, we extracted the instantaneous phase of the δ-band signal and the instantaneous amplitude of the low-γ–band signal. Power was defined as the squared amplitude. Epochs were aligned to the δ-phase peak (phase = 0 rad), and low-γ power was plotted time-locked to this reference. For each participant, δ phase values (−π to π) were divided into six equal bins, and low-γ amplitude samples were assigned to bins and averaged across epochs. This resulting phase–amplitude profile was normalized by the mean across all bins. For group-level analysis, participant-level binned low-γ amplitudes were normalized by the across-bin mean (within participant), and then averaged across participants within each group to quantify the group phase-locked pattern.

Text S3: Covariate-adjusted analysis of left δ/low-γ SI

To assess whether the difference between the higher and lower seizure-frequency groups in left δ/low-γ SI was explained by available clinical covariates, we performed a covariate-adjusted linear regression analysis using logit-transformed left δ/low-γ SI as the dependent variable. The model included seizure-frequency group, age, sex, log-transformed epilepsy duration, number of concomitant ASMs, benzodiazepine/barbiturate use (which may influence resting-state oscillatory activity), interictal epileptiform discharge (IED) presence, and artifact exclusion rate. Epilepsy duration was transformed using log1p because of their skewed distributions. The group coefficient represented the adjusted difference for the higher seizure-frequency group relative to the lower seizure-frequency group. The analysis was restricted to patients with complete data for all model variables.

In the covariate-adjusted regression analysis, complete data were available for 86 of 87 patients with epilepsy (lower seizure-frequency group, n = 56; higher seizure-frequency group, n = 30). After adjustment for age, sex, log1p-transformed epilepsy duration (years), number of ASMs, benzodiazepine/barbiturate us, IED presence, and artifact exclusion rate, the higher seizure-frequency group had significantly lower logit-transformed left δ/low-γ SI than the lower seizure-frequency group (β = −0.67, 95% CI −1.256 to −0.076, P = 0.027; adjusted R² = 0.14). These findings suggest that the difference between the higher and lower seizure-frequency groups in left δ/low-γ PAC was not fully explained by the available clinical covariates.

Text S4: Bilateral mean SI comparison

When δ/low-γ SI values from the left and right frontal bipolar channels were averaged to obtain a bilateral mean SI, the higher seizure-frequency group (median [IQR] 0.018 [0.014, 0.026]) showed a significant reduction relative to the healthy group (median [IQR] 0.029 [0.019, 0.046]) (P = 0.013, rank-biserial correlation = 0.39, two-sided Wilcoxon rank-sum test with Holm correction; Fig. S2). In contrast, the bilateral mean SI did not differ significantly between the lower seizure-frequency group (median [IQR] 0.025 [0.017, 0.037]) and higher seizure-frequency group (P = 0.12, rank-biserial correlation = 0.25, two-sided Wilcoxon rank-sum test with Holm correction). The absolute-agreement ICC between left and right SI values was 0.61.

Text S5: Age-adjusted and sensitivity analyses

To assess potential confounding by age, we fitted a robust linear regression model with bisquare weighting using logit-transformed δ/low-γ SI from the left frontal bipolar channel as the outcome, group as the primary predictor, and age as a covariate. Prespecified contrasts between the higher seizure-frequency group and the healthy group and between the higher and lower seizure-frequency groups were tested as linear contrasts of the regression coefficients. For interpretability, adjusted SI and 95% CI were estimated at the cohort mean age on the logit scale and back-transformed to the SI scale using the inverse logit.

In the regression analysis, the higher seizure-frequency group showed significantly lower SI than healthy participants (logit difference = −0.66 [95% CI −1.10 to −0.24], P = 0.0025, two-sided t test) and the lower seizure-frequency group (logit difference = −0.51 [95% CI −0.91 to −0.12], P = 0.011, two-sided t test). When estimating adjusted SI at the cohort mean age (43.3 years) and back-transforming to the SI scale, adjusted SI was 0.031 [95% CI 0.024–0.040] for the healthy group, 0.027 [95% CI 0.022–0.034] for the lower seizure-frequency group, and 0.016 [95% CI 0.012–0.022] for the higher seizure-frequency group.

As a design-based sensitivity analysis, we created age-balanced subsamples via nearest-neighbor matching within ±5 years (without replacement) and compared SI between groups. In the matched subsamples (higher seizure-frequency group vs healthy group: N = 28; higher seizure-frequency group vs lower seizure-frequency group: N = 29; median Δage = 0), SI remained significantly lower in the higher seizure-frequency group than in healthy participants (P = 0.0011, two-sided Wilcoxon rank-sum test) and the lower seizure-frequency group (P = 0.0012, two-sided Wilcoxon rank-sum test).

Text S6: Artifact-related sensitivity analyses

For artifact-related sensitivity analyses, we first calculated the artifact exclusion rate for each participant as the number of visually rejected epochs divided by the number of candidate epochs. Participants with an artifact exclusion rate greater than 20% were excluded in a sensitivity analysis, and the primary left δ/low-γ SI group comparison was repeated. In a separate sensitivity analysis, we excluded participants with unusually high low-γ power. Participant-level mean 35–55 Hz power was calculated for each bipolar channel, and low-γ power outliers were defined as participants whose mean low-γ power exceeded Q3 + 1.5 × IQR in either the left or right bipolar channel. For both sensitivity analyses, group comparisons were performed using two-sided Wilcoxon rank-sum tests, and P values were corrected across the three pairwise group comparisons using the FDR procedure.

The proportions of visually rejected epochs were 43 of 2,585 epochs (1.7%) in healthy participants, 210 of 3,374 epochs (6.2%) in the lower seizure-frequency group, and 210 of 1,816 epochs (11.6%) in the higher seizure-frequency group. Thus, the proportion of rejected epochs was highest in the higher seizure-frequency group. Artifact exclusion rates differed significantly among groups (Kruskal–Wallis test, P=0.00097; Supplementary Table 3 and 4).

After excluding participants with an artifact exclusion rate greater than 20%, left δ/low-γ SI remained significantly lower in the higher seizure-frequency group than in both healthy participants and the lower seizure-frequency group (healthy group vs higher seizure-frequency group: FDR-corrected P=0.0010, rank-biserial correlation = 0.534; lower seizure-frequency group vs higher seizure-frequency group: FDR-corrected P=0.0010, rank-biserial correlation = 0.497; Supplementary Table 5).

In the separate sensitivity analysis excluding participants whose mean 35–55 Hz power exceeded Q3 + 1.5 × IQR in either bipolar channel, left δ/low-γ SI also remained significantly lower in the higher seizure-frequency group than in both healthy participants and the lower seizure-frequency group (healthy group vs higher seizure-frequency group: FDR-corrected P=0.00021, rank-biserial correlation = 0.560; lower seizure-frequency group vs higher seizure-frequency group: FDR-corrected P=0.00021, rank-biserial correlation = 0.538; Supplementary Table 5). These findings indicate that the primary left δ/low-γ SI result was robust to the exclusion of participants with high artifact burden or unusually high low-γ power.

Text S7: Sensitivity analysis excluding extreme slow-transient epochs

To assess whether the primary SI finding was driven by high-amplitude δ activity or blink-like slow transients, we performed a sensitivity analysis excluding epochs with extreme slow-band deflections. This procedure was not intended to classify all high-amplitude slow activity as artifact, because physiological δ activity may also exhibit large amplitudes. Rather, it was designed to determine whether the SI finding depended on epochs particularly susceptible to slow-transient- or waveform-shape-related spurious PAC.

For each participant and bipolar channel, we calculated two measures for every artifact-free 10-s epoch: the maximum envelope amplitude of the 1–3 Hz δ-band signal, corresponding to the phase-providing band used in the primary PAC analysis, and the peak-to-peak amplitude of the 0.5–4 Hz slow-band signal, capturing large slow deflections potentially associated with blink-like transients. An epoch was classified as an extreme slow-transient epoch when either measure exceeded Q3 + 3 × IQR calculated within that participant and channel. Epochs meeting this criterion in either bipolar channel were excluded. SI was then recalculated using the remaining epochs, and the primary left δ/low-γ SI group comparison was repeated using two-sided Wilcoxon rank-sum tests with FDR correction across the three pairwise comparisons.

Using the extreme slow-transient exclusion criterion, 450 of 7,312 artifact-free epochs (6.15%) were excluded, leaving 6,862 epochs for PAC analysis. The proportions of excluded epochs were similar across groups: 157 of 2,542 epochs in healthy participants (6.18%), 191 of 3,164 epochs in the lower seizure-frequency group (6.04%), and 102 of 1,606 epochs in the higher seizure-frequency group (6.35%).

After exclusion, left δ/low-γ SI remained significantly lower in the higher seizure-frequency group than in healthy participants (median [IQR], 0.0171 [0.00891–0.0262] vs 0.0276 [0.0185–0.0496]; two-sided Wilcoxon rank-sum test, rank-biserial correlation = 0.413, FDR-corrected P=0.00750) and the lower seizure-frequency group (0.0171 [0.00891–0.0262] vs 0.0308 [0.0161–0.0425]; rank-biserial correlation = 0.365, FDR-corrected P=0.00811). No significant difference was observed between healthy participants and the lower seizure-frequency group (FDR-corrected P=0.743). These findings indicate that the primary left δ/low-γ SI result was not driven solely by epochs containing extreme δ amplitudes or large slow deflections.

Text S8: Control analysis for δ-waveform shape

To examine whether the δ/low-γ PAC findings were attributable to nonsinusoidal δ-waveform properties, we quantified δ-waveform asymmetry and sharpness in the left bipolar. Within each artifact-free 10-s epoch retained for analysis, the EEG was band-pass filtered at 1–3 Hz using a zero-phase FIR filter. δ cycles were defined from trough to trough; the largest intervening peak was used for each cycle. Rise–decay symmetry was calculated as the trough-to-peak rise time divided by the trough-to-trough cycle period. Peak sharpness was calculated as the peak voltage minus the mean voltage at ±50 ms from the peak, whereas trough sharpness was calculated as the mean voltage at ±50 ms from the trough minus the trough voltage. Mean extrema sharpness was defined as the average of peak and trough sharpness. Cycle-level measurements were aggregated for each participant using the median.

Group differences were assessed using Kruskal–Wallis tests, followed by two-sided Wilcoxon rank-sum tests with Benjamini–Hochberg FDR correction across the three pairwise comparisons for each feature. In patients with epilepsy, a multiple linear regression model was fitted with the logit-transformed left δ/low-γ SI as the dependent variable:

logit(SI) = β0 + β1(higher seizure-frequency group) + β2(δ rise–decay symmetry) + β3(δ mean extrema sharpness) + ε

The lower seizure-frequency group was used as the reference category.

Neither δ rise–decay symmetry nor mean extrema sharpness differed significantly among the healthy group, lower seizure-frequency group, and higher seizure-frequency group (Kruskal–Wallis P=0.838 and P=0.247, respectively); none of the pairwise comparisons was significant after FDR correction. In the regression analysis including all 87 patients with epilepsy, the higher seizure-frequency group coefficient remained significantly negative after adjustment for both waveform features (β=-0.564, SE = 0.220, 95% CI −1.001 to −0.126, P=0.012). Rise–decay symmetry (β=-113.31, P=0.0037) and mean extrema sharpness (β=0.385, P<0.001) were also independently associated with logit-transformed SI. The model explained 27.3% of the variance (Adjusted R² = 0.247). Thus, although δ-waveform properties were related to SI, the association between the higher seizure-frequency group and reduced left δ/low-γ SI persisted after accounting for δ-waveform asymmetry and sharpness.

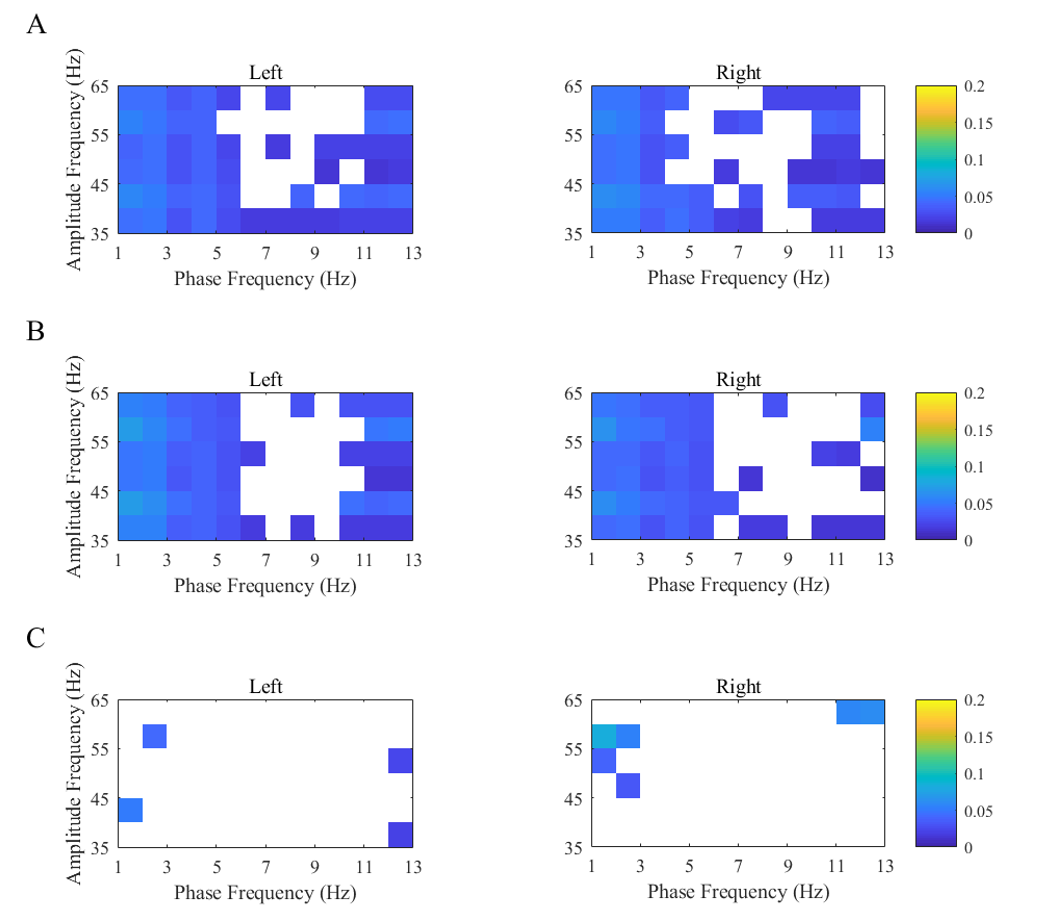

Supplementary Fig S1. Comparison of the true Synchronization Index (SI) with shuffled SI values. The analysis is shown for (A) healthy group (n = 46), (B) the lower seizure-frequency group (n = 57), and (C) the higher seizure-frequency group (n = 30). Only frequency band pairs with a significant difference from the shuffled data are displayed (two-sided Wilcoxon signed-rank test, FDR).

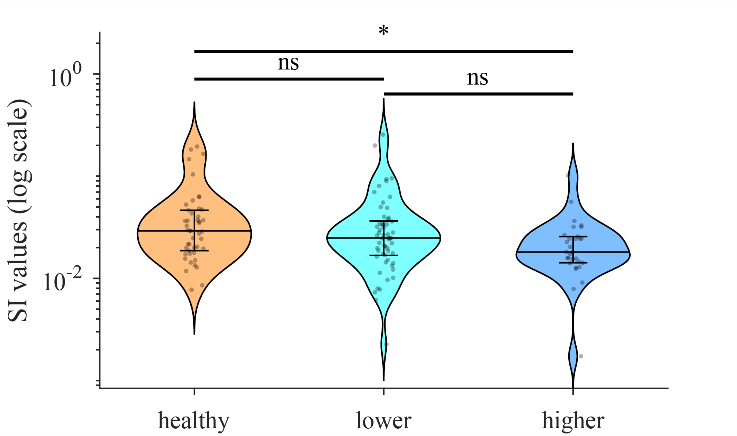

Supplementary Fig S2. Comparison of the δ/low-γ synchronization index (SI) across groups (n as in Fig. 2), averaged across both frontal bipolar channels. The horizontal line indicates median; circle markers indicate mean; error bars indicate the interquartile range (IQR) (healthy group vs higher seizure-frequency group, *P < 0.05, two-sided Wilcoxon rank-sum test with Holm correction). Abbreviations: ns, not significant; healthy, healthy group; lower, lower seizure-frequency group; higher, higher seizure-frequency group.

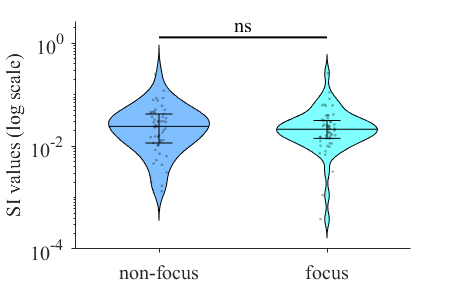

Supplementary Fig S3. Comparison of δ/low γ Synchronization Index (SI) between the non-focus and the focus side of focal epilepsy patients (n = 53). The horizontal line indicates median; error bars indicate the interquartile range (IQR) (two-sided Wilcoxon signed-rank test). Abbreviations: ns, not significant.

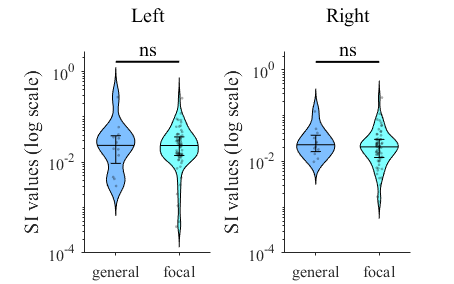

Supplementary Fig S4. Comparison of the mean δ/low γ Synchronization Index (SI) between generalized epilepsy (n = 12) and focal epilepsy (n = 63). The horizontal line indicates median; error bars indicate the interquartile range (IQR) (two-sided Wilcoxon rank sum tests). Abbreviations: ns, not significant; Left, left frontal bipolar; Right, right frontal bipolar.

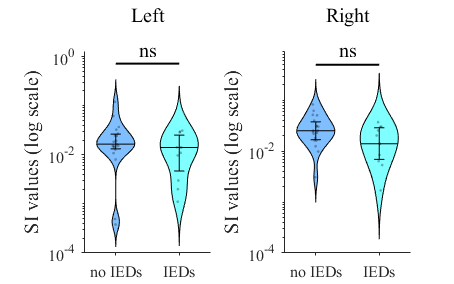

Supplementary Fig S5. Comparison of the mean δ/low γ Synchronization Index (SI) between the patients with no interictal epileptiform discharges (IEDs) (n = 19) and those with IEDs (n = 11). The horizontal line indicates median; error bars indicate the interquartile range (IQR) (two-sided Wilcoxon rank sum tests). Abbreviations: ns, not significant; Left, left frontal bipolar; Right, right frontal bipolar.

**Supplementary Table 1. Additional clinical and EEG recording characteristics of patients with epilepsy**

| Variable |  | Lower seizure-frequency group | Higher seizure-frequency group | P value |
| --- | --- | --- | --- | --- |
| Epilepsy duration | years, median [IQR] | 14.0 [7.0-23.8] | 18.0 [9.8-26.8] | 0.36 |
| Seizure days/year | median [IQR] | 1.0 [0.0-3.0] | 30.0 [24.0-57.0] | <0.001 |
| EEG recording start time | median [IQR] | 11:34 [10:38-13:28] | 11:33 [11:03-13:15] | 0.589 |
| Number of ASMs | median [IQR] | 2 [1-3] | 3 [2-4] | 0.044 |
| Monotherapy | n (%) | 17 (29.8%) | 5 (16.7%) | 0.206 |
| Polytherapy | n (%) | 40 (70.2%) | 25 (83.3%) | 0.206 |
| ≥3 ASMs | n (%) | 24 (42.1%) | 18 (60.0%) | 0.122 |
| Benzodiazepine/barbiturate use | n (%) | 12 (21.1%) | 10 (33.3%) | 0.299 |
| Sodium-channel blocker use | n (%) | 44 (77.2%) | 27 (90.0%) | 0.243 |
| Levetiracetam/SV2A ligand use | n (%) | 29 (50.9%) | 12 (40.0%) | 0.373 |
| Valproate use | n (%) | 15 (26.3%) | 9 (30.0%) | 0.802 |
| Perampanel use | n (%) | 10 (17.5%) | 12 (40.0%) | 0.036 |
| Focal aware seizure | n (%) | 11 (19.3%) | 7 (23.3%) | 0.782 |
| Focal impaired-awareness seizure | n (%) | 20 (35.1%) | 15 (50.0%) | 0.25 |
| Any tonic-clonic seizure | n (%) | 25 (43.9%) | 10 (33.3%) | 0.368 |
| Other/unclassified seizure type | n (%) | 3 (5.3%) | 1 (3.3%) |  |
| Prior epilepsy surgery | n (%) | 3 (5.3%) | 2 (6.7%) |  |

Continuous or ordinal variables were compared using the Wilcoxon rank-sum test for two-group comparisons. Categorical variables were compared using Fisher’s exact test.

| **Supplementary Table 2. Specifications of the HARU-2** | |
| --- | --- |
| **Specification** | **Data** |
| Regulatory status | Class II medical device  PMDA Certification No. 304AFBZX00012000 |
| Sensor size | 42mm x 67mm x 22mm |
| Sensor weight | 42g |
| ChL/R position | 30 mm lateral to the left/right and 20 mm inferior to ChZ |
| Approximate 10–20 correspondence | ChL and ChR approximately correspond to the Fp1 and Fp2 regions, respectively |
| Sampling rate | 1000 Hz |
| Input referred noise | < 1 μVpp |
| Anti-aliasing LPF | −3 dB cutoff ≈ 0.27×Fs |
| Communication standard | Bluetooth 5.0 (BLE) |
| Electrode Sheet thickness | < 50 μm |
| Electrode Sheet weight | < 1.0g |
| Resistance | 300Ω |
| Moisture permeability | 2700 g/m²/day |
| Sheet stretchability | 200% |
| Biocompatibility | Confirmed according to ISO 10993 |

**Supplementary Table 3. Artifact rejection data**

|  | Healthy | Lower seizure-frequency group | Higher seizure-frequency group |
| --- | --- | --- | --- |
| Candidate epochs, n | 2585 | 3374 | 1816 |
| Rejected epochs, n (%) | 43 (1.7) | 210 (6.2) | 210 (11.6) |
| Participant-level retained epoch rate, median [IQR], % | 100 [100–100] | 100 [98.28–100] | 94.87 [83.05–100] |
| Participants with >20% exclusion, n (%) | 1 (2.2) | 6 (10.5) | 7 (23.3) |

**Supplementary Table 4. Artifact rejection group comparisons**

| Comparison | P value |
| --- | --- |
| Overall (Kruskal–Wallis) | <0.001 |
| Healthy vs lower | 0.17 |
| Healthy vs higher | <0.001 |
| Lower vs higher | 0.017 |

Participant-level exclusion rates were compared among the three groups using the Kruskal–Wallis test, followed by pairwise two-sided Wilcoxon rank-sum tests. Pairwise P values were adjusted for multiple comparisons using the Benjamini–Hochberg false discovery rate (FDR) procedure.

**Supplementary Table 5. Sensitivity analyses of left δ/low-γ SI after exclusion of participants with high artifact burden or high low-γ power**

|  | Exclusion of participants with artifact rejection rate >20% | Exclusion of participants with high 35–55 Hz power |
| --- | --- | --- |
| Healthy, n | 45 | 40 |
| Lower seizure-frequency group, n | 51 | 51 |
| Higher seizure-frequency group, n | 23 | 26 |
| Healthy vs lower, FDR-adjusted P | 0.87 | 0.88 |
| Healthy vs higher, FDR-adjusted P | 0.001 | 0.00021 |
| Lower vs higher, FDR-adjusted P | 0.001 | 0.00021 |

Abbreviations: healthy, healthy group; lower, lower seizure-frequency group; higher, higher seizure-frequency group.

**Supplementary Table 6. EEG power by frequency band**

| Channel | Band | Healthy group (n = 46) | Lower seizure-frequency group (n = 57) | Higher seizure-frequency group (n = 30) |
| --- | --- | --- | --- | --- |
| Right | δ | 160 ± 190 82 [43, 160] | 1700 ± 1.2 × 10⁴ 120 [55, 220] | 170 ± 200 84 [53, 180] |
|  | θ | 5.3 ± 7.6 3.0 [1.4, 6.0] | 10 ± 30 5.2 [2.2, 7.9] | 5.8 ± 5.2 4.5 [2.6, 6.5] |
|  | α | 1.5 ± 2.1 0.96 [0.54, 1.5] | 2.2 ± 4.1 1.3 [0.67, 2.0] | 1.6 ± 1.1 1.3 [0.73, 1.9] |
|  | β | 0.60 ± 0.79 0.33 [0.23, 0.69] | 0.84 ± 1.5 0.46 [0.35, 0.80] | 0.86 ± 1.0 0.56 [0.33, 0.76] |
|  | low-γ | 0.29 ± 0.33 0.17 [0.092, 0.36] | 0.46 ± 1.4 0.19 [0.12, 0.29] | 0.50 ± 0.73 0.18 [0.097, 0.49] |
|  | high-γ | 0.18 ± 0.23 0.11 [0.051, 0.23] | 0.28 ± 0.90 0.10 [0.055, 0.17] | 0.31 ± 0.43 0.11 [0.054, 0.29] |
| Left | δ | 160 ± 190 94 [47, 190] | 190 ± 470 110 [44, 170] | 180 ± 220 120 [53, 250] |
|  | θ | 9.4 ± 29 3.2 [1.4, 5.9] | 5.7 ± 6.1 4.2 [1.8, 6.8] | 5.3 ± 4.2 4.7 [2.7, 6.2] |
|  | α | 2.7 ± 8.7 0.85 [0.56, 1.6] | 1.4 ± 1.4 1.1 [0.55, 1.8] | 1.5 ± 1.1 1.3 [0.89, 1.9] |
|  | β | 0.81 ± 2.0 0.33 [0.21, 0.69] | 0.57 ± 0.54 0.41 [0.24, 0.68] | 0.82 ± 1.2 0.54 [0.32, 0.78] |
|  | low-γ | 0.25 ± 0.27 0.17 [0.085, 0.34] | 0.28 ± 0.39 0.16 [0.094, 0.29] | 0.44 ± 0.65 0.17 [0.096, 0.48] |
|  | high-γ | 0.13 ± 0.098 0.090 [0.055, 0.17] | 0.18 ± 0.31 0.087 [0.040, 0.18] | 0.26 ± 0.35 0.094 [0.049, 0.27] |

Power is expressed in µV². Values in the descriptive table are shown as mean ± SD (first line) and median [IQR] (second line).

**Supplementary Table 7. Pairwise group comparisons and effect sizes of power across frequency bands**

| Channel | Band | Group comparison | FDR-adjusted P | Rank-biserial r |
| --- | --- | --- | --- | --- |
| Right | δ | Healthy vs lower | 0.67 | -0.12 |
|  |  | Healthy vs higher | 0.68 | -0.057 |
|  |  | Lower vs higher | 0.97 | 0.070 |
|  | θ | Healthy vs lower | 0.22 | -0.24 |
|  |  | Healthy vs higher | 0.26 | -0.23 |
|  |  | Lower vs higher | 0.97 | 0.057 |
|  | α | Healthy vs lower | 0.23 | -0.22 |
|  |  | Healthy vs higher | 0.26 | -0.26 |
|  |  | Lower vs higher | 0.99 | -0.028 |
|  | β | Healthy vs lower | 0.22 | -0.24 |
|  |  | Healthy vs higher | 0.26 | -0.21 |
|  |  | Lower vs higher | 0.99 | -0.016 |
|  | low-γ | Healthy vs lower | 0.68 | -0.086 |
|  |  | Healthy vs higher | 0.68 | -0.10 |
|  |  | Lower vs higher | 0.99 | -0.0023 |
|  | high-γ | Healthy vs lower | 0.81 | 0.049 |
|  |  | Healthy vs higher | 0.68 | -0.058 |
|  |  | Lower vs higher | 0.97 | -0.092 |
| Left | δ | Healthy vs lower | 0.90 | -0.026 |
|  |  | Healthy vs higher | 0.68 | -0.067 |
|  |  | Lower vs higher | 0.97 | -0.060 |
|  | θ | Healthy vs lower | 0.67 | -0.13 |
|  |  | Healthy vs higher | 0.26 | -0.21 |
|  |  | Lower vs higher | 0.97 | -0.046 |
|  | α | Healthy vs lower | 0.68 | -0.086 |
|  |  | Healthy vs higher | 0.26 | -0.23 |
|  |  | Lower vs higher | 0.97 | -0.13 |
|  | β | Healthy vs lower | 0.67 | -0.11 |
|  |  | Healthy vs higher | 0.26 | -0.21 |
|  |  | Lower vs higher | 0.97 | -0.11 |
|  | low-γ | Healthy vs lower | 0.98 | -0.0038 |
|  |  | Healthy vs higher | 0.68 | -0.087 |
|  |  | Lower vs higher | 0.97 | -0.094 |
|  | high-γ | Healthy vs lower | 0.81 | 0.053 |
|  |  | Healthy vs higher | 0.68 | -0.075 |
|  |  | Lower vs higher | 0.97 | -0.11 |

Pairwise comparisons were performed using two-sided Wilcoxon rank-sum tests. Positive rank-biserial r indicates higher power in the first-named group; negative r indicates higher power in the second-named group. P values were adjusted using the Benjamini–Hochberg false discovery rate procedure. Abbreviations: healthy, healthy group; lower, lower seizure-frequency group; higher, higher seizure-frequency group.

**Supplementary Table 8.** **Alpha power, delta power, and log delta/alpha ratio across groups**

|  | Metric | Healthy group  (n = 46) | Lower seizure-frequency group (n = 57) | Higher seizure-frequency group (n = 30) |
| --- | --- | --- | --- | --- |
| Right | α power | 0.96 [0.54, 1.5] | 1.3 [0.67, 2.0] | 1.3 [0.73, 1.9] |
|  | δ power | 82 [43, 160] | 120 [55, 220] | 84 [53, 180] |
|  | log₁₀(δ/α) | 2.0 [1.7, 2.1] | 1.9 [1.7, 2.1] | 1.9 [1.6, 2.1] |
| Left | α power | 0.85 [0.56, 1.6] | 1.1 [0.55, 1.8] | 1.3 [0.89, 1.9] |
|  | δ power | 94 [47, 190] | 110 [44, 170] | 120 [53, 250] |
|  | log₁₀(δ/α) | 2.0 [1.8, 2.1] | 1.9 [1.7, 2.2] | 1.9 [1.7, 2.1] |

Alpha and delta power are expressed in µV². Values in the descriptive table are shown as median [IQR]. The log₁₀(δ/α) ratio is dimensionless.

**Supplementary Table 9.** **Statistical comparisons of alpha power, delta power, and log delta/alpha ratio among groups**

|  | Metric | Kruskal–Wallis P | Healthy vs lower, P | Healthy vs higher, P | Lower vs higher, P |
| --- | --- | --- | --- | --- | --- |
| Right | α power | 0.087 | 0.057 | 0.062 | 0.83 |
|  | δ power | 0.17 | 0.071 | 0.18 | 0.98 |
|  | log δ/α ratio | 0.72 | 0.43 | 0.61 | 0.91 |
| Left | α power | 0.26 | 0.46 | 0.098 | 0.32 |
|  | δ power | 0.58 | 0.73 | 0.45 | 0.32 |
|  | log δ/α ratio | 0.68 | 0.85 | 0.58 | 0.36 |

Pairwise comparisons were performed using two-sided Wilcoxon rank-sum tests. Abbreviations: healthy, healthy group; lower, lower seizure-frequency group; higher, higher seizure-frequency group.

**Supplementary Table 10. Synchronization Index (SI) across frequency band pairs in each group**

| Channel | Band pair | Healthy | Lower seizure-frequency | Higher seizure-frequency |
| --- | --- | --- | --- | --- |
| Right | δ/low-γ | 0.023 [0.013, 0.053] | 0.020 [0.012, 0.030] | 0.024 [0.014, 0.031] |
|  | θ/low-γ | 0.015 [0.0072, 0.028] | 0.010 [0.0055, 0.018] | 0.010 [0.0065, 0.015] |
|  | α/low-γ | 0.015 [0.0084, 0.025] | 0.012 [0.0070, 0.022] | 0.011 [0.0066, 0.021] |
|  | β/low-γ | 0.025 [0.011, 0.036] | 0.022 [0.012, 0.047] | 0.027 [0.014, 0.049] |
|  | δ/high-γ | 0.024 [0.015, 0.052] | 0.029 [0.018, 0.055] | 0.032 [0.015, 0.065] |
|  | θ/high-γ | 0.019 [0.0090, 0.034] | 0.018 [0.013, 0.028] | 0.022 [0.011, 0.049] |
|  | α/high-γ | 0.015 [0.010, 0.028] | 0.016 [0.011, 0.022] | 0.019 [0.013, 0.035] |
|  | β/high-γ | 0.033 [0.015, 0.084] | 0.036 [0.022, 0.068] | 0.050 [0.022, 0.11] |
| Left | δ/low-γ | 0.028 [0.018, 0.047] | 0.029 [0.016, 0.043] | 0.015 [0.011, 0.027] |
|  | θ/low-γ | 0.012 [0.0080, 0.018] | 0.012 [0.0060, 0.020] | 0.013 [0.0076, 0.018] |
|  | α/low-γ | 0.014 [0.0069, 0.026] | 0.014 [0.0079, 0.023] | 0.014 [0.0094, 0.019] |
|  | β/low-γ | 0.020 [0.012, 0.046] | 0.019 [0.011, 0.039] | 0.027 [0.011, 0.053] |
|  | δ/high-γ | 0.027 [0.017, 0.054] | 0.031 [0.018, 0.053] | 0.024 [0.014, 0.041] |
|  | θ/high-γ | 0.019 [0.011, 0.027] | 0.017 [0.0091, 0.030] | 0.017 [0.011, 0.025] |
|  | α/high-γ | 0.019 [0.0099, 0.033] | 0.015 [0.010, 0.025] | 0.016 [0.010, 0.023] |
|  | β/high-γ | 0.039 [0.021, 0.062] | 0.035 [0.017, 0.068] | 0.038 [0.014, 0.093] |

Values in the descriptive table are shown as median [IQR]. Abbreviations: healthy, healthy group; lower seizure-frequency, lower seizure-frequency group; higher seizure-frequency, higher seizure-frequency group.

**Supplementary Table 11. P-values for group differences in Synchronization Index (SI) across frequency band pairs**

| Channel | PAC pair |  | Kruskal–Wallis P | Healthy vs lower | Healthy vs higher | Lower vs higher |
| --- | --- | --- | --- | --- | --- | --- |
| Right | δ/low-γ | P value | 0.98 | 0.97 | 0.97 | 0.97 |
|  |  | Rank-biserial r |  | 0.13 | 0.097 | -0.073 |
|  | θ/low-γ | P value | 0.92 | 0.97 | 0.97 | 0.97 |
|  |  | Rank-biserial r |  | 0.21 | 0.23 | -0.012 |
|  | α/low-γ | P value | 0.98 | 0.97 | 0.97 | 0.97 |
|  |  | Rank-biserial r |  | 0.16 | 0.17 | 0.022 |
|  | β/low-γ | P value | 0.98 | 0.98 | 0.97 | 0.97 |
|  |  | Rank-biserial r |  | 0.0053 | -0.1 | -0.096 |
|  | δ/high-γ | P value | 0.98 | 0.97 | 0.97 | 0.98 |
|  |  | Rank-biserial r |  | -0.088 | -0.048 | 0.0047 |
|  | θ/high-γ | P value | 0.98 | 0.97 | 0.97 | 0.97 |
|  |  | Rank-biserial r |  | -0.039 | -0.16 | -0.09 |
|  | α/high-γ | P value | 0.98 | 0.97 | 0.97 | 0.97 |
|  |  | Rank-biserial r |  | 0.012 | -0.17 | -0.19 |
|  | β/high-γ | P value | 0.98 | 0.97 | 0.97 | 0.97 |
|  |  | Rank-biserial r |  | 0.014 | -0.14 | -0.17 |
| Left | δ/low-γ | P value | 0.014 | 0.97 | 0.025 | 0.025 |
|  |  | Rank-biserial r |  | 0.041 | 0.47 | 0.43 |
|  | θ/low-γ | P value | 0.98 | 0.97 | 0.97 | 0.97 |
|  |  | Rank-biserial r |  | -0.03 | 0.017 | 0.032 |
|  | α/low-γ | P value | 0.98 | 0.97 | 0.97 | 0.97 |
|  |  | Rank-biserial r |  | 0.011 | 0.035 | 0.012 |
|  | β/low-γ | P value | 0.98 | 0.97 | 0.97 | 0.97 |
|  |  | Rank-biserial r |  | 0.05 | -0.074 | -0.12 |
|  | δ/high-γ | P value | 0.98 | 0.97 | 0.97 | 0.97 |
|  |  | Rank-biserial r |  | -0.045 | 0.12 | 0.16 |
|  | θ/high-γ | P value | 0.98 | 0.97 | 0.97 | 0.97 |
|  |  | Rank-biserial r |  | 0.037 | 0.042 | -0.036 |
|  | α/high-γ | P value | 0.98 | 0.97 | 0.97 | 0.97 |
|  |  | Rank-biserial r |  | 0.084 | 0.13 | 0.039 |
|  | β/high-γ | P value | 0.98 | 0.97 | 0.97 | 0.97 |
|  |  | Rank-biserial r |  | 0.062 | 0.019 | -0.03 |

Pairwise comparisons were performed using two-sided Wilcoxon rank-sum tests. Positive rank-biserial r indicates higher SI in the first-named group; negative r indicates higher SI in the second-named group. P values were adjusted using the Benjamini–Hochberg false discovery rate procedure. Abbreviations: healthy, healthy group; lower, lower seizure-frequency group; higher, higher seizure-frequency group.
